# Radiologist-Rated Source-Report Fidelity of LLM-Generated Hindi Summaries of English CT Reports: An Exploratory Retrospective Two-Rater Pilot Study

**DOI:** 10.64898/2026.12.22.26371268

**Authors:** Lovely Kaushal, Rushank Goyal, Shivam Patel, Swati Goyal

## Abstract

**Background:** Radiology reports are information-dense, technical English-language documents, intended for clinicians and difficult for Hindi-speaking patients in India to understand. We evaluate Aarogya, a custom bilingual web application that uses GPT-4o to generate structured English and Hindi explanations from English CT radiology reports, assessing the source-report fidelity of its Hindi summaries in a two-rater exploratory pilot using a purpose-designed, eight-domain fidelity rubric.

**Methods:** We retrospectively evaluated 137 CT reports of the abdomen (*n* = 44), head/brain (*n* = 47), and chest (*n* = 46). Each report was processed through Aarogya, a web application that used GPT-4o to generate Hindi-language summaries for each report. A radiologist with 2 years and another with 20 years of experience independently scored each summary across eight domains on a 0-2 pt scale (maximum: 16). Total scores were compared using the Wilcoxon signed-rank test and Bland–Altman analysis. Agreement across individual scoring domains and qualitative discrepancies identified by radiologists were also examined. Subsequently, a third radiologist who had not participated in the original scoring reviewed 29 flagged events.

**Results:** Mean total scores were 15.50±1.16 for the junior rater and 15.77±0.62 for the senior rater. The mean paired difference was −0.28 points (95% CI, −0.47 to −0.08; W=197.5; p=0.0062) with Bland–Altman limits of agreement of −2.53 to 1.97. Both raters assigned a score of 16/16 to 69.3% of reports. Perfect modality/region identification was achieved for all 137 reports by both raters. 29 flagged events were recorded in 23 reports. Independent adjudication classified 4 as acceptable summarization, 10 as minor/linguistic discrepancies or potentially confusing wording, 10 as clinically meaningful errors, and 4 as potentially safety-relevant errors. 1 emphysema omission case remained context-dependent.

**Conclusion:** GPT-4o-generated Hindi summaries showed high radiologist-rated source-report fidelity in this exploratory pilot. The findings mainly provide preliminary feasibility evidence from a clinical accuracy perspective but do not yet establish patient readability or comprehension, clinical safety, or comparative performance against human or alternative model approaches. Although the flagged events underwent independent review by a third senior radiologist, prospective, reproducible, comparative, and patient-centered validation with multi-expert adjudication is required before clinical deployment.

## Introduction

Radiology reports are one of the important information-dense documents in clinical practice. The reports are mainly written for referring clinicians and include technical jargon, abbreviations, anatomic descriptors, measurements, and differential considerations; the level of detailing is necessary for clinical decision-making [1]. But these English-written reports limit direct patient understanding, especially those who are comfortable in regional languages and vernacular tongues. Even with increasing digital access to medical reports, patients and their relatives may depend on clinicians or other intermediaries to interpret technical English-language findings. In low-resource settings, patients take the reports directly from imaging centers and may not visit the clinician for follow-up. This may result in incomplete understanding, anxiety, delayed follow-up, or misinterpretation of imaging findings.

Large language models (LLMs) have created new possibilities of converting complicated medical text into simplified, patient-friendly explanations [2]. In the radiology context, the potential applications include report simplification, structured reporting support, multi-lingual translation, patient education, and discharge communication [3, 4]. However, using LLMs for medical reports requires stringent validation as errors may include missing clinically important findings, incorrect laterality, altered measurements, under/over-reassurance, and fabrication of unsupported findings [5, 6].

Although earlier work on radiology-report simplification largely focused on English-language outputs, several studies have directly examined Hindi-language translation and bilingual simplification [7–9]. Sarangi et al. evaluated nine radiology reports using ChatGPT-3.5, with eight radiologists rating the generated responses; they reported that the Hindi translations were not suitable for patient communication [7]. Gupta et al. compared GPT-4o, GPT-4, Gemini, and Claude Opus on 100 CT report impressions using two prompts and bilingual reference translations; a radiologist identified nine misinterpretations and two omissions among 800 generated translations, and translation metrics varied with prompt wording [8]. Garg et al. developed a bilingual oncology-report simplification pipeline, screened five LLMs, and prospectively evaluated 100 CT reports using two radiologists; discrepancies were resolved by consensus rather than formal inter-rater reliability analysis [9]. These studies demonstrate that Hindi-language radiology simplification has been directly investigated and that model selection, prompt wording, clinical fidelity, and linguistic quality warrant separate assessment.

We create and evaluate Aarogya, a bilingual web application using a fixed GPT-4o prompt to generate structured Hindi explanations from English CT radiology reports. While prior studies have explored Hindi translation and even lightly structured simplification, Aarogya employs a predefined bilingual, machine-readable output schema that organizes patient-facing information into four corresponding sections in English and Hindi.

The primary objective was to assess radiologist-rated fidelity of the generated Hindi summaries to the source English reports across eight predefined domains. Secondary objectives were to characterize inter-rater agreement and to describe annotated instances of unsupported additions, omissions, severity distortion, and problematic terminology. This study evaluated source-report fidelity only and did not assess readability, patient comprehension, acceptability, or clinical utility. It was conceived as a first-stage technical feasibility study. A separate prospective study design is required for evaluation of patient or clinician understanding, communication of urgency and follow-up, and comparison with human or alternative-model summaries.

## Methods

### Study design and raters

This retrospective exploratory pilot study used archived CT reports evaluated under a prospectively defined rating protocol. Assessments were done by a junior with two years of experience in radiology and a senior with twenty years of experience in radiology. Raters scored each Hindi summary independently and were blinded to each other’s assessments throughout. Before the main evaluation, both raters independently scored three pilot CT reports which were not included in the final dataset. An initial consensus discussion was done to align scoring interpretation across domains. Feedback from this step was used only to standardize rubric application, not to alter the prompt. The predefined scoring form and rubric were fixed before the main evaluation and were not modified after the ratings had been completed.

### Source reports and eligibility

Anonymized English CT reports were retrieved from the digital archive of tertiary academic institution in central India. Patient consent was obtained for the use of anonymized reports for study and publication. Consent specifically covered processing of deidentified report text by a third party AI service.

#### Inclusion criteria

1. Reports authored in English by board-certified radiologists.
2. Reports related to the abdomen, chest, and head/brain.
3. Routine diagnostic examinations

#### Exclusion criteria

1. Incomplete records (without the examination header or findings)
2. Reports lacking a formal impression section.

The complete reports were processed through Aarogya to generate Hindi summaries before evaluation, and no human editing of LLM outputs was performed prior to rating.

### Sampling and study period

Reports were obtained from the institutional archive for the period 10 March 2026 to 20 March 2026. Reports were selected randomly after application of the predefined eligibility criteria. The unit of analysis was the CT report. Only one examination per patient was included.

### LLM and prompting framework

The study used OpenAI’s GPT-4o Application Programming Interface (API), without task-specific fine-tuning, to generate structured bilingual explanations of English CT reports. Each report was processed once on March 21, 2026, through an OpenAI-compatible Chat Completions endpoint using the model alias gpt-4o, with a maximum output length of 2,000 tokens and fixed JSON response mode (json_object). A fixed user prompt preceded the report text, while the system prompt instructed the model to generate explanations suitable for a Hindi-speaking patient at a seventh-grade reading level, organized into four paired English/Hindi sections: test/scan and body part examined, key findings, plain-language meaning, and next steps. The model was instructed to use everyday Hindi, explain unavoidable medical terms in parentheses, maintain a clear and calm tone without minimizing serious findings, and explain the report rather than make diagnoses. The idea behind asking for a simplified explanation in English and then Hindi, repeated per section, instead of directly asking for the simplified Hindi explanation, was to decompose the two steps of simplification and translation for the model. By first simplifying each section in English, the model has additional context that can be leveraged via its attention mechanism when generating the same section in Hindi.

Model inference was facilitated by Aarogya, a custom bilingual web application hosted on Replit, with a React/TypeScript frontend and an Express.js backend. The backend invoked GPT-4o using the OpenAI Node.js SDK configured for Replit AI Integrations.

The complete system and user prompts, along with the API request configuration, are provided in Supplementary Material S1.

### Dataset assembly

A total of 311 rater-level scoring entries were initially identified from the archive. Data cleaning standardized rater labels, report identifiers, and body-region labels. Seven records were excluded because of incomplete report identifiers or rater seniority. For each rater–report combination, the first chronological submission was retained, resulting in the removal of 24 duplicate submissions. Six additional unpaired rater-level records were excluded. The final study sample included 137 CT reports, each independently scored by both junior and senior raters for a total of 274 evaluations (Fig 1).

**Figure 1.**
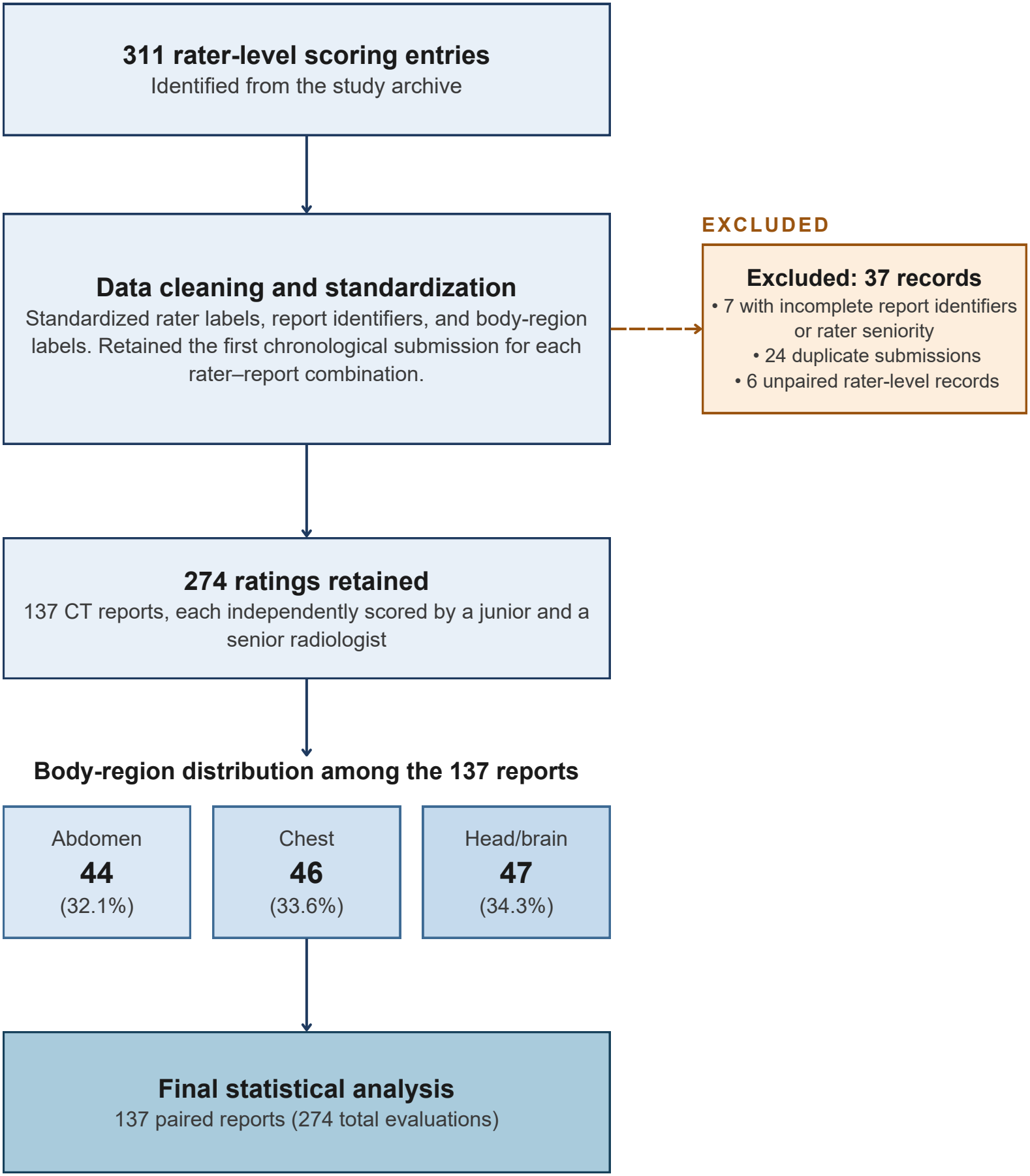
Dataset assembly and paired-rater flow. Rater-level entries were cleaned and paired to yield 137 reports with two independent ratings each (274 ratings).

### Study size

This exploratory pilot included all eligible paired reports available within the defined sampling frame. No prior sample size calculation was performed. Estimates are therefore presented with confidence intervals where available and should be interpreted as exploratory rather than definitive measures of model performance.

### Dataset composition

### Rating rubric and reference standard

The rubric was designed for this exploratory study with an eye towards future adoption by researchers and radiologists working on LLM domain evaluation. Its eight domains provide a structured framework for assessing the fidelity of LLM-generated radiology report summaries to their source reports, allowing distinct aspects of performance to be evaluated individually as well as collectively. Each Hindi summary was scored on eight domains: correct modality/region, primary diagnosis correctness, laterality preservation (if applicable), inclusion of key positive findings, retention of clinically important negative findings, preservation of numerical measurements, absence of fabricated/unsupported findings, and appropriate uncertainty language. Each domain was scored on a three-point scale (0 = incorrect/poor, 1 = partially correct, 2 = fully correct), yielding a maximum composite score of 16. The scoring rubric is provided in Supplementary Material S2. The rubric was internally validated by radiologists at the study institution and was used to assess source-report fidelity. We caution that this internal validation does not establish its general validity as a measure of patient safety or clinical outcomes.

Applicability-specific indicators were not prospectively retained for several conditional domains. Consequently, laterality, measurement, key-negative-finding, and uncertainty-language percentages use the full sample denominator and may overestimate performance if non-applicable cases were scored as fully correct. These domain-specific estimates should therefore be regarded as exploratory.

The source English report was the fidelity reference. This comparison did not independently verify the radiological diagnosis against the images. Where the findings and impression sections disagreed, the impression was treated as the primary reference. An incidental finding that the reporting radiologist had confined to the findings section and deliberately excluded from the impression was not automatically counted as an omission error.

### Scope of evaluation

The study was pre-specified as a radiologist-rated source-report fidelity assessment. It did not include patient, caregiver, referring clinician, or Hindi-language expert evaluation of readability, comprehension, communication of urgency, follow-up recommendation, emotional impact, or acceptability. No human-translation, alternative summarization strategy, or alternative-model comparator was included. These outcomes require separate prospective comparative and patient-centered evaluation.

### Annotation taxonomy

Free-text annotations flagged during rating were classified into three types by adapting existing medical-LLM error frameworks [6, 10].

a. Unsupported addition (fabrication), suggesting the content appears in Hindi output with no basis in the source report.
b. Completeness error (finding omission), suggesting a clinically significant finding in the source report is absent in the Hindi output.
c. Faithfulness error (severity distortion), suggesting a finding correctly identified but with clinical magnitude under/over-represented.

Each event was additionally graded as major or minor according to the study rubric. The original free-text annotations were retained as rater-annotated signals and were not used to modify the original two-rater scores.

### Statistical analysis

#### Independent adjudication of flagged events

After completion of the original two-rater assessment, all 29 flagged events were reviewed by a third senior radiologist who had not participated in the original scoring. The source English report was compared with the corresponding generated Hindi Summary by the adjudicator who also recorded the events in four categories representing acceptable summarization, a minor discrepancy (including linguistic or terminology related discrepancies), a clinically meaningful error, or a potentially safety-relevant error. Potential effects on diagnosis, urgency, and follow-up were also recorded. The original two-rater scores and the original adjudication taxonomy were not changed by the adjudication.

Continuous scores were summarized as mean ± standard deviation, median (IQR), and proportions with 95% Wilson confidence intervals (CIs) where available. Paired comparisons used the two-sided Wilcoxon signed-rank test. Bland-Altman analysis was used to describe the mean paired difference and limits of agreement. Cohen’s kappa is presented for domain-level ratings, and intraclass correlation coefficients (ICC [2,1], absolute agreement) with 95% CIs are presented for the composite total score and domain-level ratings as secondary descriptive measures. These estimates were interpreted cautiously because most scores were concentrated at the upper boundary. Subgroup analyses were by body region with Bonferroni and Benjamini-Hochberg false discovery rate (FDR) correction for the three regional comparisons. Other domain-level p values are exploratory and unadjusted unless stated otherwise. Concordant submaximal ratings were defined as both raters assigning a score below 2 to the same domain for the same report. Analyses were performed using Python 3.12, SciPy 1.11, and scikit-learn 1.4; p < 0.05 was considered statistically significant.

ICC(2,1) denotes a single-measure, two-way random-effects, absolute-agreement intraclass correlation coefficient. Because the two radiologists were deliberately selected to represent different experience levels rather than randomly sampled from a broader rater population, these ICC estimates are descriptive and should not be interpreted as reliability estimates generalizable to all radiologists. For the ordinal 0–2 domain scores, weighted kappa would be a useful complementary agreement measure; it was not reported in the current analysis.

## Results

### Overall scores and rater agreement

Mean total score ± SD was 15.50 ± 1.16 (median 16, IQR 15-16, range 11–16) for the junior rater and 15.77 ± 0.62 (median 16, IQR 16-16, range 12–16) for the senior rater. Perfect scores of 16/16 were reported in 78.8% (95% CI 71.3-84.8) of junior and 83.9% (76.9-89.1) of senior evaluations, with both raters simultaneously assigning 16/16 in 69.3% (61.2-76.4). The mean paired difference (junior minus senior) was −0.28 points (95% CI −0.47 to −0.08; W=197.5, p=0.006), small relative to the 16-point scale. Bland–Altman limits of agreement were −2.53 to +1.97 (Figure 2), indicating a small mean offset but non-negligible report-level variation between raters. The composite total-score ICC(2,1) was 0.225 (95% CI, 0.07 to 0.37), indicating low absolute agreement in the near-ceiling score distribution.

**Figure 2.**
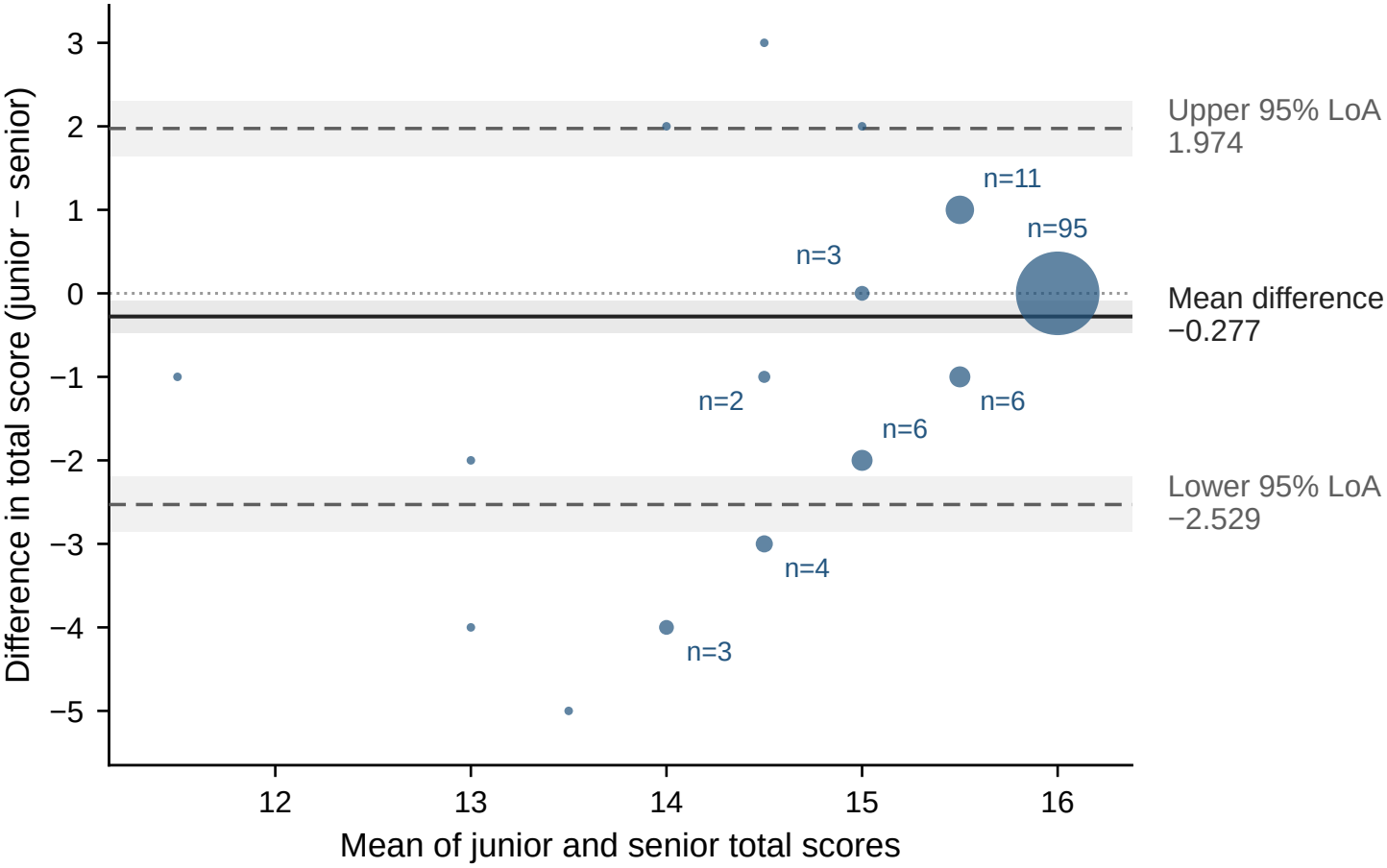
Bland-Altman plot of junior and senior total scores (n=137). Differences are calculated as junior minus senior; horizontal lines indicate the mean difference and 95% limits of agreement. Marker areas are proportional to the number of coincident observations; numerical labels identify their frequencies. Shaded regions indicate approximate 95% confidence intervals.

### Within-region comparison of rater scores

The senior radiologist assigned significantly higher scores than junior radiologists for abdominal CT reports (15.64 ±0.87 vs.14.95 ±1.58; W=27; unadjusted p= 0.0057). This difference remains statistically significant after Bonferroni and FDR correction (adjusted p=0.0171). Chest (p=0.8756) and head (p=0.3049) comparisons remained non-significant under both correction methods. These analyses compare the two raters within each region and do not establish that model performance differed between body regions.

Data are paired within body region. Perfect score indicates 16/16. Adjusted p values are shown for the three within-region comparisons. These are rater comparisons, not direct between-region performance comparisons.

### Domain-level ratings

Modality/region identification was perfect in both rater groups (2.00 ± 0.00). The proportions receiving 2/2 for primary diagnosis (junior 97.1%, and senior 97.8%), laterality (97.8% vs 100%), key positives (89.8% vs 93.4%), key negatives (96.4% vs 98.5%), measurement preservation (93.4% vs 100%), absence of unsupported content (89.1% vs 99.3%), and uncertainty language (90.5% vs 88.3%) for the junior vs senior raters, respectively (Table 3). Agreement coefficients were low or not estimable for several domains because of near-ceiling distributions and, in some domains, zero variance for one rater. The domain-level p values are exploratory and should not be interpreted as evidence of rater seniority effects. Because applicability-specific denominators were unavailable, percentages for laterality, key negative findings, measurements, and uncertainty language should be interpreted cautiously.

**Table 1.** Composition of the final dataset (n=137 reports; 274 ratings).

| **Body region** | **Paired reports, n** | **Junior ratings, n** | **Senior ratings, n** | **Dataset, %** |
|---|---|---|---|---|
| Abdomen | 44 | 44 | 44 | 32.1 |
| Chest | 46 | 46 | 46 | 33.6 |
| Head/brain | 47 | 47 | 47 | 34.3 |
| Total | 137 | 137 | 137 | 100 |

**Table 2.**
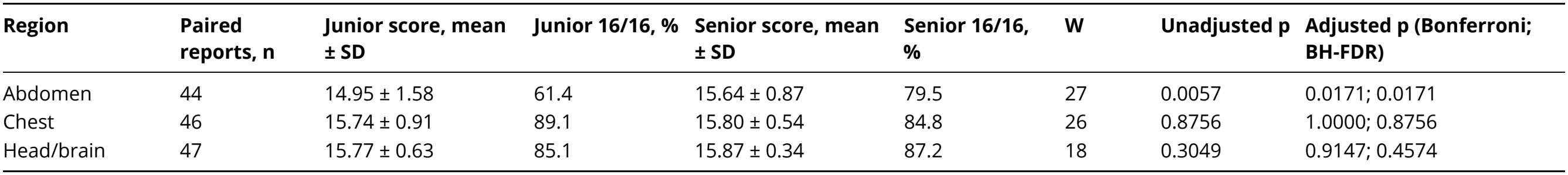
Total scores by body region and rater.

| **Region** | **Paired reports, n** | **Junior score, mean ± SD** | **Junior 16/16, %** | **Senior score, mean ± SD** | **Senior 16/16, %** | **W** | **Unadjusted p** | **Adjusted p (Bonferroni; BH-FDR)** |
|---|---|---|---|---|---|---|---|---|
| Abdomen | 44 | 14.95 ± 1.58 | 61.4 | 15.64 ± 0.87 | 79.5 | 27 | 0.0057 | 0.0171; 0.0171 |
| Chest | 46 | 15.74 ± 0.91 | 89.1 | 15.80 ± 0.54 | 84.8 | 26 | 0.8756 | 1.0000; 0.8756 |
| Head/brain | 47 | 15.77 ± 0.63 | 85.1 | 15.87 ± 0.34 | 87.2 | 18 | 0.3049 | 0.9147; 0.4574 |

**Table 3.** Domain-level full-score rates, mean scores, and agreement statistics.

| **Domain** | **Junior: full score, %; mean ± SD** | **Senior: full score, %; mean ± SD** | **Cohen κ** | **p value** | **ICC(2,1) (95% CI)** |
|---|---|---|---|---|---|
| Modality/region | 100; 2.00 ± 0.00 | 100; 2.00 ± 0.00 | NA | 1.000 | NA |
| Primary diagnosis | 97.1; 1.97 ± 0.17 | 97.8; 1.98 ± 0.15 | -0.026 | 0.7055 | -0.026 (-0.19 to 0.14) |
| Laterality | 97.8; 1.98 ± 0.15 | 100; 2.00 ± 0.00 | 0.000 | 0.0833 | 0.000 (-0.16 to 0.17) |
| Key positive findings | 89.8; 1.90 ± 0.30 | 93.4; 1.93 ± 0.25 | 0.197 | 0.2253 | 0.198 (0.03 to 0.35) |
| Key negative findings | 96.4; 1.96 ± 0.19 | 98.5; 1.99 ± 0.12 | 0.271 | 0.1797 | 0.272 (0.11 to 0.42) |
| Measurements | 93.4; 1.91 ± 0.38 | 100; 2.00 ± 0.00 | 0.000 | 0.0062 | 0.000 (-0.16 to 0.16) |
| Absence of unsupported content | 89.1; 1.88 ± 0.37 | 99.3; 1.99 ± 0.09 | -0.013 | <0.001 | -0.011 (-0.16 to 0.14) |
| Uncertainty language | 90.5; 1.91 ± 0.29 | 88.3; 1.88 ± 0.32 | 0.268 | 0.4913 | 0.270 (0.11 to 0.42) |

Full score denotes a rating of 2/2. Percentages use all 137 reports as the denominator. Applicability-specific denominators were not available for conditional domains; estimates for laterality, measurements, key negative findings, and uncertainty language should therefore be interpreted cautiously. Jr, junior rater; Sr, senior rater; ICC, intraclass correlation coefficient; NA, not estimable. Kappa and ICC values are affected by the highly imbalanced, near-ceiling score distributions. Domain-level p values are two-sided paired Wilcoxon signed-rank tests and are exploratory unless otherwise specified.

### Annotated events and independent adjudication

Twenty-nine flagged events were recorded in 23 of 137 reports (16.8%; 95% CI, 11.5-23.9). The original annotation dataset included 2 unsupported additions, 18 omissions, and 9 severity distortions (Table 4). Because some omissions represented intentional condensation of findings that were not retained in the source-report impression, the raw annotation count should not be interpreted as a confirmed clinical error rate. On further review, 4 events were classified as acceptable summarization, 10 as minor/linguistic discrepancies or potentially confusing wording, 10 as clinically meaningful errors, 4 as potentially safety-relevant errors, and 1 emphysema omission as context dependent by a third senior radiologist The original two-rater scores were not changed. Detailed event-level adjudication is provided in Supplementary Material S4.

**Table 4.** Original-rater annotated events categorized by type (29 events in 23 reports).

| **Annotated event category** | **Events, n** | **All events, %** | **Operational definition** |
|---|---|---|---|
| Unsupported addition | 2 | 6.9 | Content in the Hindi output without support in the source English report. |
| Omission | 18 | 62.1 | Source-report content absent from the Hindi output; this category included some impression-consistent omissions that may represent acceptable summarization. |
| Severity distortion | 9 | 31.0 | A supported finding represented with an inflated or understated clinical magnitude or level of concern. |
| Total | 29 | 100 | Twenty-nine events were recorded in 23 reports; some reports contributed more than one event. |

The absence of concordant submaximal ratings in the unsupported-content domain indicates that the two raters did not independently penalize the same report in this domain. It does not exclude the possibility of genuine errors missed or interpreted differently by one rater.

### Concordant submaximal ratings

Four domains (primary diagnosis, laterality, measurements, and absence of unsupported content) assessment had zero concordant submaximal ratings. These occurred for uncertainty language (5/137, 3.6%), key positive findings (3/137, 2.2%), key negative findings (1/137, 0.7%). (Table 6). These observations identify domains in which both raters independently perceived less-than-complete fidelity. They should not be interpreted as independently adjudicated clinical errors.

**Table 5.** Relationship between domain penalties, free-text annotations, and concordant submaximal ratings in the unsupported-content domain.

| **Rating or annotation signal** | **Junior** | **Senior** | **Total** |
|---|---|---|---|
| Reports scored <2/2 for absence of unsupported content | 15 (10.9%) | 1 (0.7%) | 16 unique reports |
| Reports with a free-text annotation | - | - | 23 (16.8%) |
| Concordant submaximal rating in this domain | - | - | 0 (0%) |
| Free-text categorized events | 13 | 16 | 29 |

**Table 6.**
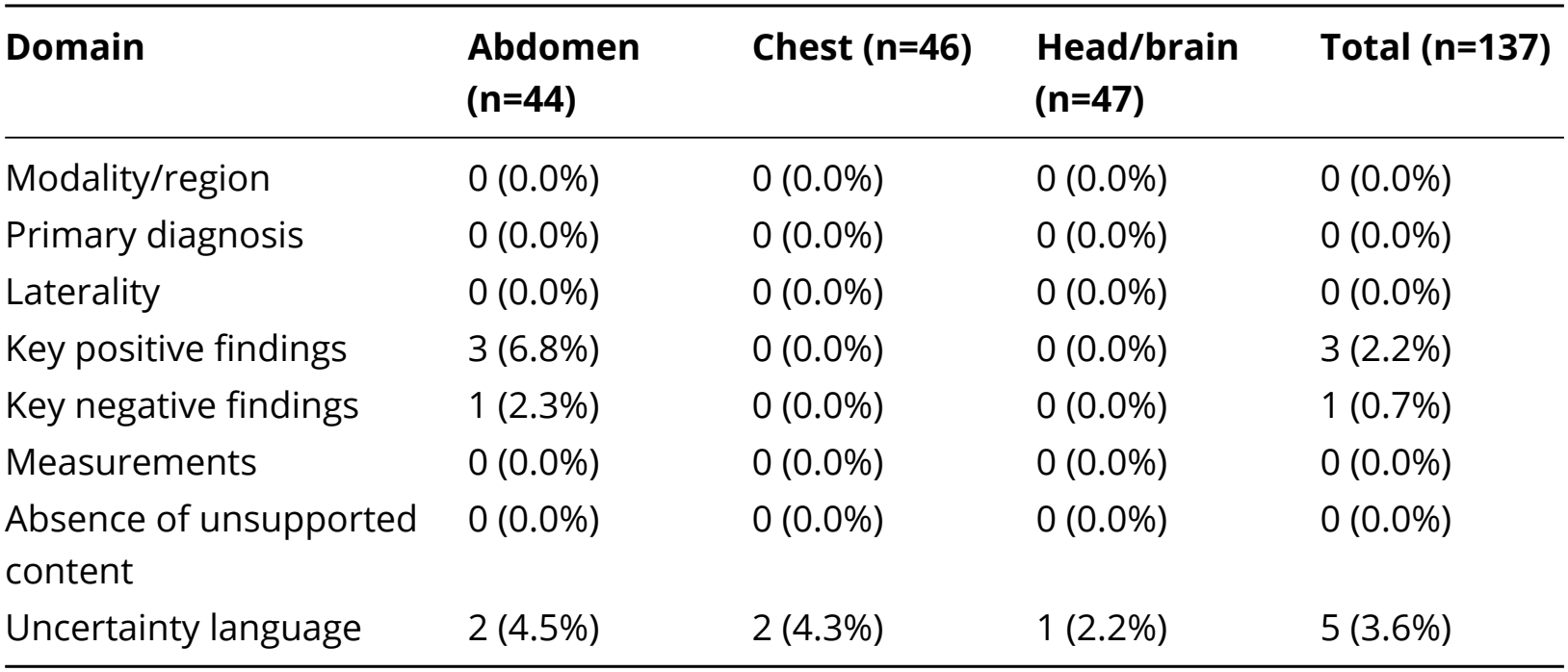
Concordant submaximal ratings by domain and body region.

A concordant submaximal rating was defined as both raters independently assigning a score below 2 to the same domain for the same report.

### Qualitative linguistic and safety observations

Representative examples are summarized here; the full list with detailed adjudication is provided in Supplementary Material S4. Abdominal summaries most often omitted incidental or postoperative context (e.g., incidentaloma, prostatomegaly) or understated severity; in one appendicitis report the urgency was softened (a potentially safety-relevant severity distortion). Chest summaries occasionally lost context (e.g., known malignancy history) and understated severity where a gross loculated effusion was rendered “थोड़ा तरल” (small amount of fluid). Potentially confusing lexical choices included “जानवरिया नलिका” for trachea. Head summaries showed severity understatement and non-standard terms. Chronic lacunar infarcts as “पुरानी चोट,” or “old injury”, pneumocephalus as “हवा के छेद” or “air holes” and left temporal convexity mistranslated as “मंदिर,” or “temple” (a place of worship). These examples show that high source-report fidelity scores do not establish linguistic naturalness or patient comprehension. They support evaluation by Hindi-language experts and patients and development of a controlled radiology lexicon and terminology-safety checks. A proposed Hindi lexicon and list of prohibited phrases for future development are provided in Supplementary Material S3; these were not used in the original evaluation.

## Discussion

In this retrospective two-rater pilot, a standardized GPT-4o prompt generated Hindi summaries that generally preserved information contained in the source English CT reports. Both raters assigned near-ceiling aggregate scores, but the Bland-Altman analysis and low or unstable domain-level agreement coefficients indicate that report-level assessments were not fully interchangeable. Because only one junior and one senior radiologist participated, observed differences between the two raters should be interpreted as individual rater effects rather than evidence of an experience- or seniority-related effect. These findings should be interpreted as preliminary evidence of technical-feasibility study rather than as validation of a patient-facing communication tool.

Previous studies have shown that conventional radiology reports are often written above recommended patient reading levels and that LLMs can generate plainer English summaries while generally preserving clinical information [11-15]. The present study extends this line of work to Hindi output and distinguishes unsupported additions, omissions, and severity distortions. However, unlike studies that directly assessed readability or user understanding, our study evaluated only fidelity to the source English report. Source-report fidelity is a necessary first step, but it is not sufficient to establish that intended users can understand the summary, recognize urgency, or correctly interpret follow-up recommendations.

The three most directly relevant Hindi-language studies differ from the present evaluation in complementary ways. Sarangi et al. assessed nine reports with eight radiologists, providing a larger rater panel but a much smaller report sample [7]. Gupta et al. compared four models and two prompts on 100 report impressions, using human-prepared Hindi references and one radiologist for error review [8]. Garg et al. prospectively validated a bilingual pipeline on 100 colorectal-cancer CT reports using two radiologists, but do not report formal inter-rater reliability [9]. The present study instead evaluated complete CT reports across three anatomical regions, retained two independent primary ratings, and separately reviewed flagged events with a third radiologist. These methodological differences preclude direct numerical comparisons; the studies should be viewed as complementary evaluations of model translation that increase the available literature and consensus in this area while offering multiple system design and implementation ideas to future researchers and practitioners.

The annotated events provide a more clinically informative signal than the aggregate score alone. Independent adjudication showed that not every flagged event represented a clinically important error. 4 events were considered as acceptable summarization, 10 as minor/linguistic discrepancies or potentially confusing wording, 10 as clinically meaningful errors, 4 as potentially safety-relevant errors, and 1 emphysema omission as context dependent. The potentially safety-relevant events included softened appendicitis urgency, understatement of a gross loculated pleural effusion, underemphasis of subdural hemorrhage, and omission of intraventricular extension of hemorrhage. These findings illustrate why a high average score cannot by itself establish patient-facing safety.

These results support further development of Hindi report-simplification tools but not autonomous patient use. The present retrospective dataset was not designed for patient or clinical evaluation. A separate prospective study will be needed for future studies. Before deployment, the system should be evaluated for comprehension, readability, emotional impact, urgency communication, and appropriate next-step advice among patients with different literacy levels and Hindi-language backgrounds. Comparative evaluation against human-prepared patient friendly summaries and/or alternative LLM approaches is also needed.

### Safety and implementation considerations

The present application used GPT-4o by OpenAI, but future studies might want to update their methodology to more advanced models as they are released. Additionally, adding a controlled Hindi radiology terminology set and prohibited-phrase or mistranslation checks may reduce lexical errors. Human oversight remains necessary because technically faithful summaries can still be linguistically confusing or clinically misleading. Deployed systems will also need further safety, privacy, and efficiency considerations to be met that were not studied in the current work.

### Limitations

This study has several limitations. First, although the eight-domain fidelity rubric was internally validated by radiologists, further validation in independent settings is needed to establish its generalizability as a rubric. Its scores should therefore not be interpreted as a validated measure of clinical safety or patient-facing quality. Second, only one junior and one senior radiologist rated the outputs, so experience-related effects cannot be separated from individual rating style. Third, although the 29 flagged events independently reviewed by an additional third senior radiologist, this was a single-adjudicator review rather than a multi-member adjudication panel and one context-dependent emphysema omission case suggests subjectivity. Fourth, the study did not include patients, caregivers, Hindi-language experts, or referring clinicians and therefore did not evaluate readability, comprehension, possible anxiety, or understanding of follow-up recommendations, or clinical usefulness. These are planned to be done as a follow-up study. Fifth, no comparator such as human-prepared Hindi summaries, an alternative summarization strategy, or another language model was included. Hence, the reported scores cannot be interpreted as evidence of comparative superiority compared to manual human-based translation. Lastly, the reports came from a single institution and were limited to CT examinations and one Hindi prompt, without external validation.

### Future work

Clinician/patient-facing evaluation should include objective Hindi readability measures, comprehension testing, recall of urgency, and follow-up instructions, emotional impact, and subgroup analyses by literacy and language background. Comparative testing should include human-prepared patient friendly Hindi summaries and/or alternative LLM or summarization approaches. External datasets, additional modalities, multiple reproducible model versions, repeated generations, and workflow analyses should be included before clinical integration into PACS, RIS, or patient portals.

### Contribution of the study

This exploratory pilot provides an initial radiologist-rated evaluation of source-report fidelity for Hindi summaries generated from English CT reports, together with event-level independent adjudication of flagged qualitative concerns. The results identify preliminary feasibility signals and specific linguistic hazards that can inform a more rigorous, comparative, multi-adjudicator, and patient-centric prospective validation study.

## Conclusion

A standardized GPT-4o prompt generated Hindi summaries of English CT reports with high radiologist-rated source-report fidelity in this exploratory single-institution pilot. Independent review of the 29 flagged events by a third senior radiologist identified a mixture of acceptable summariztaion, minor/linguistic discrepancies, clinically meaningful errors, and potentially safety-relevant errors. Therefore, the framework should be considered investigational and these findings should not be taken as evidence of patient comprehension, clinical safety, or comparative effectiveness. Prospective, reproducible, comparative, multi-adjudicator, and patient-centered validation is required before clinical use, but the results add to the growing body of evidence.

## Supplementary materials

S1 (complete prompting framework), S2 (radiologist scoring rubric), S3 (proposed Hindi radiology lexicon and prohibited phrases), and S4 (event-level adjudication of annotated discrepancies).

## Ethics and consent

The Institutional Ethics Committee of Gandhi Medical College, Bhopal, approved the study (protocol 336/IEC/2025). Consent covered use of deidentified reports and third-party AI processing as described in the manuscript. All reports were deidentified and fully anonymized before external processing. Additionally, the Aarogya application did not persist any report texts or generated summaries.

## Data availability

Requests for access to the underlying deidentified study data may be directed to Swati Goyal and are subject to any applicable institutional and ethical approvals.

## Acknowledgments

The authors gratefully acknowledge the support provided by the Multidisciplinary Research Unit (MRU), a research facility established by the Department of Health Research (DHR) at Gandhi Medical College, Bhopal.

## Declaration of GenAI use in manuscript preparation

During the writing process of this paper, the authors used ChatGPT (OpenAI) to assist with paraphrasing, language editing, and manuscript formatting. The authors reviewed and edited the text and take full responsibility for the content of the paper.

## Author contributions

All authors contributed to study conceptualization and design. SG, LK, and SP led clinical dataset preparation, fidelity rubric development, radiological evaluation, coordination of independent adjudication, data analysis, and clinical interpretation. RG led the computational methodology, including LLM prompting, structured bilingual output design, inference workflow, and Aarogya platform development. SG prepared the initial manuscript draft, and RG contributed to methodological reporting, visualization, and manuscript revision. All authors critically reviewed and approved the final manuscript.

