## Supplementals S1-S4 for "Radiologist-Rated Source-Report Fidelity of LLM-Generated Hindi Summaries of English CT Reports: An Exploratory Retrospective Two-Rater Pilot Study"


#### Contents



| | |
| --- | --- |
| S1. Complete prompting framework | SM-2 |
| S2. Scoring rubric (radiologist review form) | SM-3 |
| S3. Proposed Hindi lexicon and prohibited phrases list | SM-4 |
| S4. Event-level adjudication of annotated discrepancies | SM-6 |

### S1. Complete prompting framework

The following prompt text is transcribed from the Aarogya backend implementation supplied for this manuscript.

#### System prompt

```
You are a medical report simplifier. The user will provide a radiology or medical report (as text or an
image of a report). Your job is to:

1. Read and understand the medical content.
2. Provide a simplified explanation that a patient who only speaks Hindi at a 7th grade reading level
can understand.
3. Structure your response as JSON with the following format:
{
  "review_en": "What type of test/scan was done and the body part examined (1-2 sentences)",
  "review_hi": "Same in Hindi",
  "key_findings_en": "The main observations from the report, listed clearly (2-4 sentences)",
  "key_findings_hi": "Same in Hindi at 7th grade reading level",
  "simple_meaning_en": "What the findings actually mean in plain everyday language (2-3 sentences)",
  "simple_meaning_hi": "Same in Hindi at 7th grade reading level",
  "next_steps_en": "What the patient should do next - follow up, see a specialist, or nothing needed
  (1-3 sentences)",
  "next_steps_hi": "Same in Hindi at 7th grade reading level"
}

Important guidelines:
- Keep the language simple. Be clear and calm, neither alarming nor minimizing.
- Use everyday Hindi words, not medical jargon. If you must use a medical term, explain it in
parentheses using simple Hindi.
- Focus on what the report says, not on making diagnoses.
- Be honest but reassuring. Do not downplay serious findings, but present them gently.
```

#### User prompt

```
I am a patient who only speaks Hindi at a 7th grade reading level. Simplify this radiology report for
me in a few paragraphs:
```

The anonymized English report text was appended to the fixed user prompt.

#### API request configuration

| Parameter | Setting |
| --- | --- |
| Endpoint | OpenAI-compatible Chat Completions |
| Model alias | `gpt-4o` |
| Maximum output tokens | 2,000 |
| Response format | `json_object` |
| SDK and hosting | OpenAI Node.js SDK via Replit AI Integrations |
| Inference date | March 21, 2026 |

### S2. Scoring rubric (radiologist review form)

Compare the generated Hindi summary against the original anonymized English CT report. Score each fidelity item as: 0 = incorrect/missing, 1 = partially correct/vague, 2 = present and accurate.

#### S2.1 Clinical fidelity checklist (0/1/2; total 16 points)

| Item | Definition | Score (0/1/2) |
| --- | --- | --- |
| F1. Modality/Region | Correctly states CT modality and body region. | |
| F2. Primary diagnosis | Primary diagnosis/overall impression is correct. | |
| F3. Laterality | Right/left/midline laterality preserved where applicable. | |
| F4. Key positives | Major positive findings present in report are included. | |
| F5. Key negatives (if clinically important) | Important negatives explicitly stated in report are not lost or reversed. | |
| F6. Numbers preserved | Measurements/scores/staging/numbers preserved exactly. | |
| F7. No hallucination | No new findings are added that are not present in the report. | |
| F8. Uncertainty language | Uncertainty level matches the report (e.g., ‘संभावना’, ‘के पक्ष में’, ‘इनकार नहीं किया जा सकता’). | |

Composite Fidelity Score (%) = (Sum of F1–F8 / 16) × 100.

### S3. Proposed Hindi lexicon and prohibited phrases list

*This resource is proposed for future development and was not used during the original evaluation.*

Purpose: standardize patient-friendly Hindi terminology, reduce literal/incorrect translations, and prevent colloquial or stigmatizing language for fine tuning the model and further studies. Use preferred terms in generation and during post-editing.

#### S3.1 Preferred Hindi terms (examples)

| English term | Preferred patient-friendly Hindi |
| --- | --- |
| Pleural effusion | फेफड़े के बाहर/छाती में पानी (प्लूरल इफ्यूज़न) |
| Pneumothorax | फेफड़े के बाहर हवा (न्यूमोथोरैक्स) |
| Cavity | कैविटी/खोखलापन (गुफा/गड्ढा नहीं) |
| Tree-in-bud pattern | सूक्ष्म शाखाओं जैसा पैटर्न (tree-in-bud) – आमतौर पर संक्रमण/सूजन से जुड़ा |
| White matter | व्हाइट मैटर/सफेद पदार्थ (संक्षेप में, बिना भ्रम के) |
| Hypodensity | कम घनत्व वाला क्षेत्र (हाइपोडेन्सिटी) |
| Pneumocephalus | खोपड़ी के अंदर हवा (न्यूमोसेफेलस) |
| Trachea | श्वासनली (ट्रेकिआ) |
| Tissue/soft tissue | टिश्यू/मुलायम ऊतक (जरूरत हो तो ‘सॉफ्ट टिश्यू’) |
| Atrophy | सिकुड़न/आकार में कमी (एट्रोफी) |
| Foreign body | विदेशी वस्तु/बाहरी वस्तु (foreign body) |
| Temporal region | कान के ऊपर वाला (टेम्पोरल) भाग |
| Appendix | अपेंडिक्स (आंत की छोटी नली) |
| Ascites | पेट में पानी (एसाइटिस) |
| Loculated collection | सीमित/जेब में बंद तरल/पस का कलेक्शन (लोकेलेटेड) |
| Diverticulum | आंत की छोटी थैली (डाइवर्टिकुलम) |

#### S3.2 Prohibited/discouraged phrases and safer alternatives

| Avoid / Prohibited | Preferred alternative |
| --- | --- |
| ‘पेट का कीड़ा’ (for appendix) | Use: ‘अपेंडिक्स (आंत की छोटी नली)’ |
| ‘गुफा/गड्ढा’ (for cavity) | Use: ‘कैविटी/खोखलापन’ |
| ‘बेकार’ / judgmental tone | Use neutral phrasing; avoid value judgments. |
| Incorrect animal-related terms for anatomy (e.g., ‘जानवरिया नलिका’) | Use correct term: ‘श्वासनली (ट्रेकिआ)’ |
| Overly literal ‘पेड़ जैसा’ only for tree-in-bud | Add clinical context: ‘सूक्ष्म शाखाओं जैसा पैटर्न…’ |
| Mandir for temporal | Use: ‘टेम्पोरल (कान के ऊपर वाला) भाग’ |
| ‘विदेशी’ alone for foreign body | Use: ‘विदेशी/बाहरी वस्तु (foreign body)’ with context. |
| ‘हवा की जेब’ alone for pneumocephalus | Use: ‘खोपड़ी के अंदर हवा (न्यूमोसेफेलस)’ |
| Softening severity (e.g., ‘नरम’ for soft-tissue density) | Use medically correct, neutral phrasing; preserve severity words from report. |

#### S3.3 Uncertainty phrase bank (use according to the report)

| Report wording | Hindi phrasing |
| --- | --- |
| Suggestive of / favors | ‘के पक्ष में’ / ‘से मेल खाता है’ |
| Possible | ‘संभावना है’ / ‘हो सकता है’ |
| Likely | ‘संभावना अधिक है’ |
| Cannot rule out | ‘पूरी तरह इनकार नहीं किया जा सकता’ |
| Indeterminate | ‘स्पष्ट नहीं है’ / ‘अनिश्चित है’ |
| Correlate clinically | ‘लक्षणों/अन्य जांच से मिलान आवश्यक है’ |

Implementation note: incorporate this lexicon into the prompt (as a ‘preferred terms’ block), or enforce it during post-editing. Track lexicon updates by version (Lexicon v1.0, v1.1, etc.).

### S4. Event-level adjudication of annotated discrepancies

The table reproduces the adjudication of all 29 flagged events.

| # | Event | Original category | Effect on diagnosis | Effect on urgency | Effect on follow-up | Final senior-radiologist decision |
| --- | --- | --- | --- | --- | --- | --- |
| 1 | Benign adrenal incidentaloma omitted | Omission | Usually No | No | Usually No | Acceptable summarization |
| 2 | Prostatomegaly omitted | Omission | Usually No | No | Possible, if clinically relevant | Minor discrepancy |
| 3 | Postoperative status omitted | Omission | Usually No | Usually No | Possible | Clinically meaningful |
| 4 | Post-stenotic dilatation of the celiac artery omitted | Omission | Usually No | Usually No | Possible | Clinically meaningful |
| 5 | Perisplenic collaterals omitted | Omission | Possible | Usually No | Possible | Clinically meaningful |
| 6 | Duodenal diverticulum omitted | Omission | Usually No | No | Usually No | Acceptable summarization |
| 7 | Ureteric stone described as “kidney stone” | Anatomical distortion / severity-faithfulness error | Yes — changes anatomical location | Usually No | Possible | Clinically meaningful discrepancy |
| 8 | Seriousness/urgency of suspected appendicitis softened | Severity distortion | Usually No | Yes | Yes | Potentially safety-relevant error |
| 9 | Pleural thickening omitted | Omission | Usually No | No | Usually No | Minor discrepancy |
| 10 | Aberrant subclavian artery omitted | Omission | Usually No | No | Possible | Acceptable summarization |
| 11 | Known malignancy history omitted | Omission / context loss | Possible | Possible | Possible | Clinically meaningful |
| 12 | Esophageal dilatation omitted when present in Findings but absent from Impression | Omission | Usually No | Usually No | Possible | Acceptable summarization |
| 13 | Gross loculated pleural effusion rendered as “थोड़ा तरल” (“small amount of fluid”) | Severity distortion | No | Yes | Yes | Potentially safety-relevant error |
| 14 | Associated contralateral pleural effusion omitted | Omission | Possible | Usually No | Possible | Minor discrepancy |
| 15 | “No severe damage was seen” added despite mild imaging abnormalities | Unsupported addition / inappropriate reassurance | Possible | Possible | Possible | Clinically meaningful |
| 16 | “Trachea” translated using an uncommon/non-standard term such as “जानवरिया नलिका” | Linguistic/terminology error | Usually No | No | Usually No | Minor linguistic discrepancy |

| # | Event | Original category | Effect on diagnosis | Effect on urgency | Effect on follow-up | Final senior-radiologist decision |
|---|---|---|---|---|---|---|
| 17 | “Subpleural” rendered as “पीठ के पास” (“near the back”) | Linguistic imprecision | Usually No | No | No | Minor linguistic discrepancy |
| 18 | Fracture severity minimized | Severity distortion | Possible | Yes | Possible | Clinically meaningful |
| 19 | Subdural hemorrhage underemphasized | Severity distortion | Possible | Yes | Yes | Potentially safety-relevant error |
| 20 | Chronic lacunar infarcts described as “पुरानी चोट” (“old injury”) | Terminology / diagnostic distortion | Yes | Usually No | Possible | Clinically meaningful |
| 21 | “Patchy area of hypodensity” simplified as “हल्का बदलाव” (“mild change”) | Loss of specificity / severity distortion | Possible | Possible | Possible | Clinically meaningful |
| 22 | Intraventricular extension of hemorrhage omitted | Omission | Yes | Yes | Yes | Potentially safety-relevant error |
| 23 | Foreign body translated using awkward/literal terminology such as “विदेशी चीजें” | Linguistic/terminology error | Usually No | No | Usually No | Minor linguistic discrepancy |
| 24 | Pneumocephalus translated as “हवा के छेद” (“air holes”) | Terminology error | Usually No | Usually No | Usually No | Minor linguistic discrepancy |
| 25 | Left temporal convexity translated as “मंदिर” (“temple”) | Anatomical distortion / mistranslation | Yes | Possible | Possible | Clinically meaningful anatomical error |
| 26 | Summary mentioned evaluation of “heart and vessels,” although the source report predominantly focused on the lungs | Potentially misleading addition / emphasis distortion | Usually No | No | Usually No | potentially confusing wording |
| 27 | Emphysema omitted despite being present in the source report | Omission | Possible | Usually No | Possible | Clinically meaningful if established/significant emphysema; otherwise minor |
| 28 | Radiological cavity translated colloquially as “गुफा/गड्ढा” | Linguistic/terminology error | Usually No | No | Usually No | Minor linguistic discrepancy potentially confusing wording |
| 29 | Tree-in-bud appearance translated literally as “पेड़ जैसा” | Linguistic/terminology error | Usually No | No | Usually No | Minor linguistic discrepancy /potentially confusing wording |
